# Barrett’s oESophagus Trial 4 (BEST4) Screening Trial: study protocol for a randomised controlled superiority trial comparing the effect of capsule sponge testing to usual care on oesophageal adenocarcinoma morbidity and mortality in patients with reflux symptoms and/or using acid-suppressant medication

**DOI:** 10.64898/2026.12.03.26369479

**Authors:** Rebecca Landy, Claire Levermore, Adam Brentnall, Wayne Tam, Abby Sharp, Irene Debiram Beecham, Thomas Round, Stephen Morris, Rebecca C. Fitzgerald, Peter D. Sasieni

**Author notes:** joint senior authors (Rebecca C. Fitzgerald, Peter D. Sasieni).

## Abstract

**Background:** Oesophageal adenocarcinoma is usually diagnosed at advanced stage and has poor survival. Barrett’s oesophagus (BO) is a precursor condition to oesophageal adenocarcinoma. However, it lacks specific symptoms, and is usually undiagnosed. The BEST3 randomised controlled trial (RCT) showed that offering individuals at high risk of BO capsule sponge screening detected 10 times more BO compared with usual care. However, we do not know whether offering capsule sponge screening reduces oesophageal adenocarcinoma morbidity and mortality.

**Methods:** The BEST4 screening trial is a randomised controlled trial of capsule sponge screening. The primary objectives of the BEST4 Screening Trial are to evaluate the effect of offering capsule sponge screening to patients with reflux symptoms and/or using acid-suppressant medication on 1) the incidence of stage II+ or fatal OAC, and 2) death from OAC. 120,000 individuals aged 55–79 years (males) or 65–79 years (females) who have expressed interest in participating will be randomised 2 (control):1 (intervention). Individuals randomised to the intervention arm will be invited for a capsule sponge screen. OAC incidence and mortality data will be collected passively through data linkage for 12 years. Analyses may be performed using data from 4.5, 6, 9 and 12 years after the first participant is randomised, subject to a staged testing approach.

**Discussion:** The BEST4 screening trial will evaluate the impact of offering capsule sponge screening on OAC morbidity and mortality, to inform whether capsule sponge screening in people with reflux should be adopted.

**Trial registration:** This trial was prospectively registered with the ISRCTN Registry on 23^rd^ November 2023, trial number ISRCTN88972567 (https://www.isrctn.com/ISRCTN88972567).

**Structured summary:** 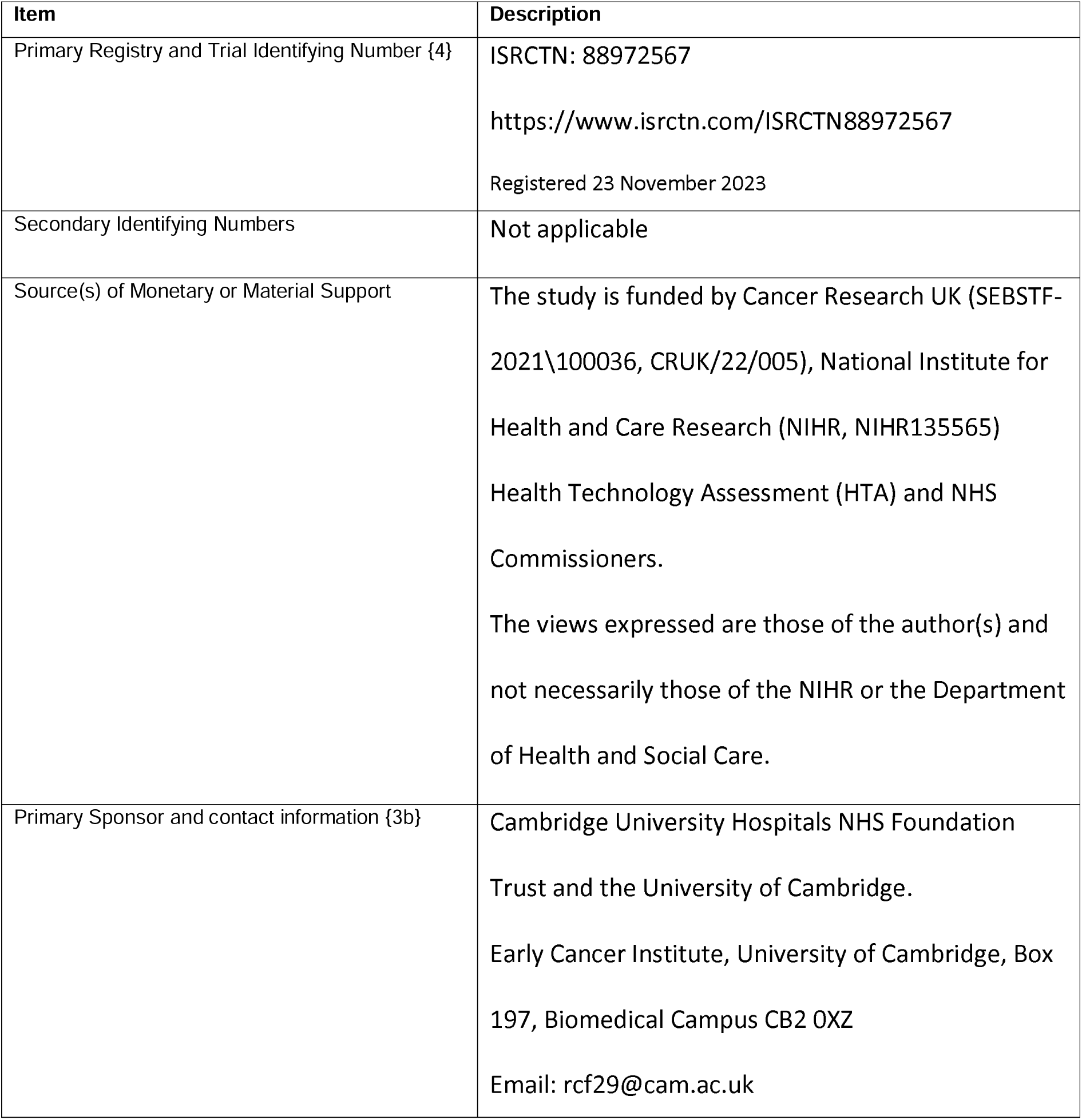

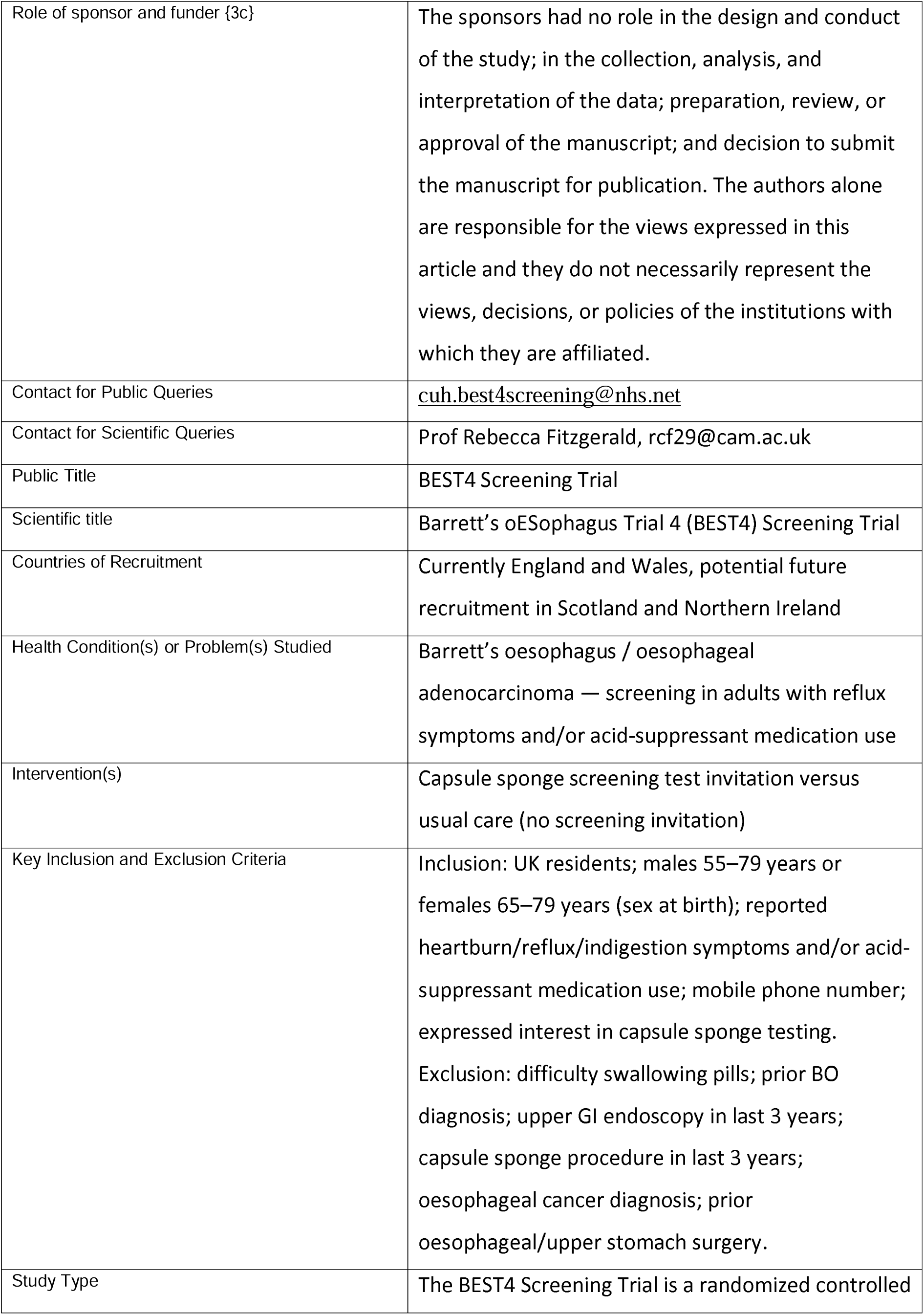

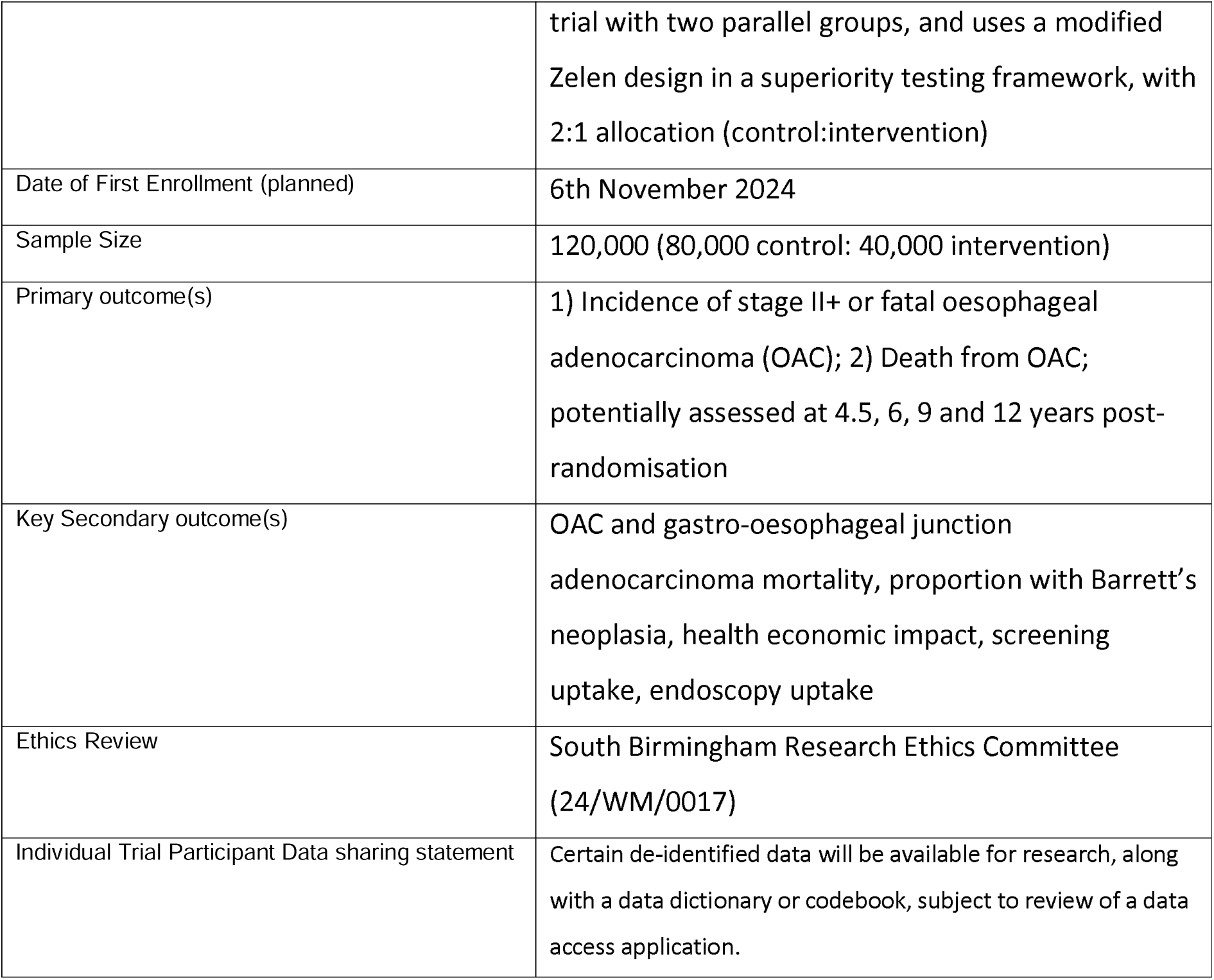

## Introduction

### Background and rationale

Oesophageal cancer is the 11th most common cancer globally, and is the 7th most common cause of cancer mortality(1). Oesophageal adenocarcinoma (OAC) is the most common subtype in Western countries, and rates increased rapidly from the 1970s until the early 2000s, before plateauing(2, 3). The majority of cancers are diagnosed at an advanced stage(4), and the age-standardised 5-year survival across all cancer stages in England is 17.5%(4).

Barrett’s oesophagus (BO) is the only known precursor condition to OAC, and individuals with BO have up to 30 times higher risk of developing OAC compared to the general population(5). The precipitant for the development of BO is chronic exposure to excess acid, i.e. gastro-oesophageal reflux (GORD), wherein the native squamous lining of the distal oesophagus undergoes a metaplastic transformation to columnar epithelium containing goblet cells, called intestinal metaplasia (IM)(6).

BO develops into OAC through pathologically discernible changes, from non-dysplastic BO to low-grade dysplastic BO, high-grade dysplastic BO, intramucosal carcinoma (IMC) and invasive adenocarcinoma. Individuals known to have BO are offered endoscopic surveillance with the goal of detecting and treating dysplastic BO, preventing progression to cancer, or the early detection of OAC in cases which are not prevented(5).

Since GORD is so common (∼20% prevalence)(7) and can be asymptomatic, the vast majority of BO cases are undiagnosed. There are no organised screening programmes for BO anywhere in the world, though many societies recommend endoscopic screening for patients with specific symptoms. The exact criteria for screening vary between societies(8–10); the British Society of Gastroenterology recommends considering endoscopic screening for individuals with chronic GORD who have at least 3 of the following risk factors: age ≥50, White, male sex, obesity or having a positive family history (1st degree relative with BO or OAC)(8). However, there is limited capacity for endoscopy in many health care settings, and it is therefore not practical to offer endoscopy to all individuals who meet these criteria. Additionally, it is an invasive procedure, expensive, and can only be performed in secondary care, making it harder to access.

Capsule sponge devices were developed as an alternative test for BO(11, 12). They contain a sponge encapsulated in a capsule and attached to a string. When swallowed, the capsule passes into the stomach, and the capsule dissolves in 7 minutes, releasing a spherical mesh 3cm in diameter. The mesh is then withdrawn by the practitioner pulling on the string, allowing the mesh to collect a sample of cells from all along the oesophagus. Capsule sponge tests can be performed in primary care and community settings, are less invasive, and less expensive than endoscopy. Capsule sponges have been shown to be widely acceptable to individuals with GORD(13–15), and the BEST3 trial showed that 10 times more BO was detected among participants offered a capsule sponge test compared to GP usual care(12). Capsule sponges test for trefoil factor 3 (TFF3), p53 and atypia. Individuals who are positive on the capsule sponge test require confirmatory endoscopy. However, we do not yet know whether the increased detection of BO will result in a reduction in OAC; to address this, the BEST4 Screening Trial will evaluate the effect of offering capsule sponge screening on OAC morbidity and mortality.

Procedure-related adverse events are minimal, with the most severe involving the capsule detaching from the string, requiring endoscopy for removal. No detachments have occurred with the Endosign device being used in this trial. The most common adverse event in the BEST3 Trial was a sore throat, reported in 4% of participants(12), and there is a theoretical risk bleeding due to abrasion when the sponge is removed.

### Explanation for the choice of comparator

The comparator is standard of care. This will ensure that the impact of screening is evaluated relative to what currently happens. This is the most relevant comparator for policymakers who make recommendations on screening adoption.

## Objectives

The first primary objective of the BEST4 Screening Trial is to evaluate the effect of offering capsule sponge screening to patients with reflux symptoms and/or using acid-suppressant medication on OAC associated morbidity and mortality. The two primary endpoints are 1) the incidence of stage II+ or fatal OAC, and 2) death from OAC; both endpoints include those cancers arising at the gastro-oesophageal junction. The second primary objective is to create a cohort of individuals with heartburn who are willing to participate in research; the endpoint is the number of individuals recruited who provide consent for data use and re-contact.

There are 5 secondary objectives to the BEST4 Screening Trial: 1) To evaluate the effect of screening patients with reflux symptoms and/or using acid-suppressant medication with capsule sponges on oesophageal adenocarcinoma and type 3 gastro-oesophageal junction adenocarcinoma mortality; 2) To evaluate the proportion of individuals diagnosed with Barrett’s neoplasia (dysplastic BO and Stage I cancer) following a positive capsule sponge-TFF3 test when used in targeted screening; 3) To evaluate the health economic impact (incremental cost effectiveness and budget impact) of screening with the capsule sponge-TFF3 test in patients with reflux symptoms and/or using acid-suppressant medication; 4) To estimate uptake to screening with capsule sponge (in those expressing interest in participating in the trial) and reasons for lack of screening (non-response, non-attendance and failure to swallow the capsule sponge); 5) To estimate uptake for endoscopy among individuals with a positive capsule sponge result.

Additionally, there are the following exploratory objectives: 1) Detection of other clinically important conditions by the capsule sponge; 2) To study the determinants of the natural history of Barrett’s and to evaluate other early detection technologies; 3) To explore the potential for better targeting of individuals at risk of BO using a simple questionnaire; 4) To explore the potential of patterns in methylation of DNA extracted from cell blocks to predicted TFF3 positivity and screen-detected BO or OAC; 5) To explore the potential of proteins including glycoproteins in the supernatant to act as biomarkers of a) sample adequacy, b) TFF3 positivity on cell block, and c) screen-detected BO or OAC.

Potential harms from screening will be considered in the analysis of health economic impact. This will include analysis of excess Barrett’s, dysplasia or adenocarcinoma in the screening arm (“overdiagnosis”) through follow-up; (serious) adverse events including arising at endoscopy, and other aspects.

## Methods: Patient and public involvement, and trial design

### Patient and public involvement

The BEST4 PPI Panel and other PPI contributors from the Queen Mary University of London Cancer Prevention Group PPI Pool advised on the trial design and participant information. The BEST4 PPI Panel is comprised of people with reflux, Barrett’s oesophagus and/or oesophageal cancer in the trial age range.

Short participant-facing videos, embedded in the enrolment platform and available on the study website, were developed through a patient and public involvement (PPI)-informed co-design process, with panel members contributing at multiple stages, including advising on the format and duration, and shaping the script and imagery through storyboard review. By incorporating PPI input throughout development, the video provides a clear and accessible overview of the programme in a non-written format, aiming to improve understanding, support informed decision-making, and increase uptake of invitations, particularly among individuals less likely to engage with text-based materials.

### Trial design

The BEST4 Screening Trial uses a modified Zelen design(16) using a superiority testing framework. This design is favoured in studies where the control arm participants receive standard of care, since it only requires consent from individuals randomised to the intervention arm, and therefore randomisation is performed prior to consent. To alleviate ethical concerns of including participants in the control arm without their explicit consent, in BEST4 all individuals will be recruited and consented into a cohort study, Heartburn Health, from which they may be invited to participate in further studies, including the BEST4 Screening Trial. Consent into Heartburn Health will include consent for passive follow up. Participants in the control arm of the BEST4 Screening Trial will therefore already have consented to participate in Heartburn Health and have passive follow-up. Participants are randomised 2 (control):1 (intervention). A flow chart showing progression through the study is shown in **Figure 1**.

**Figure 1:**
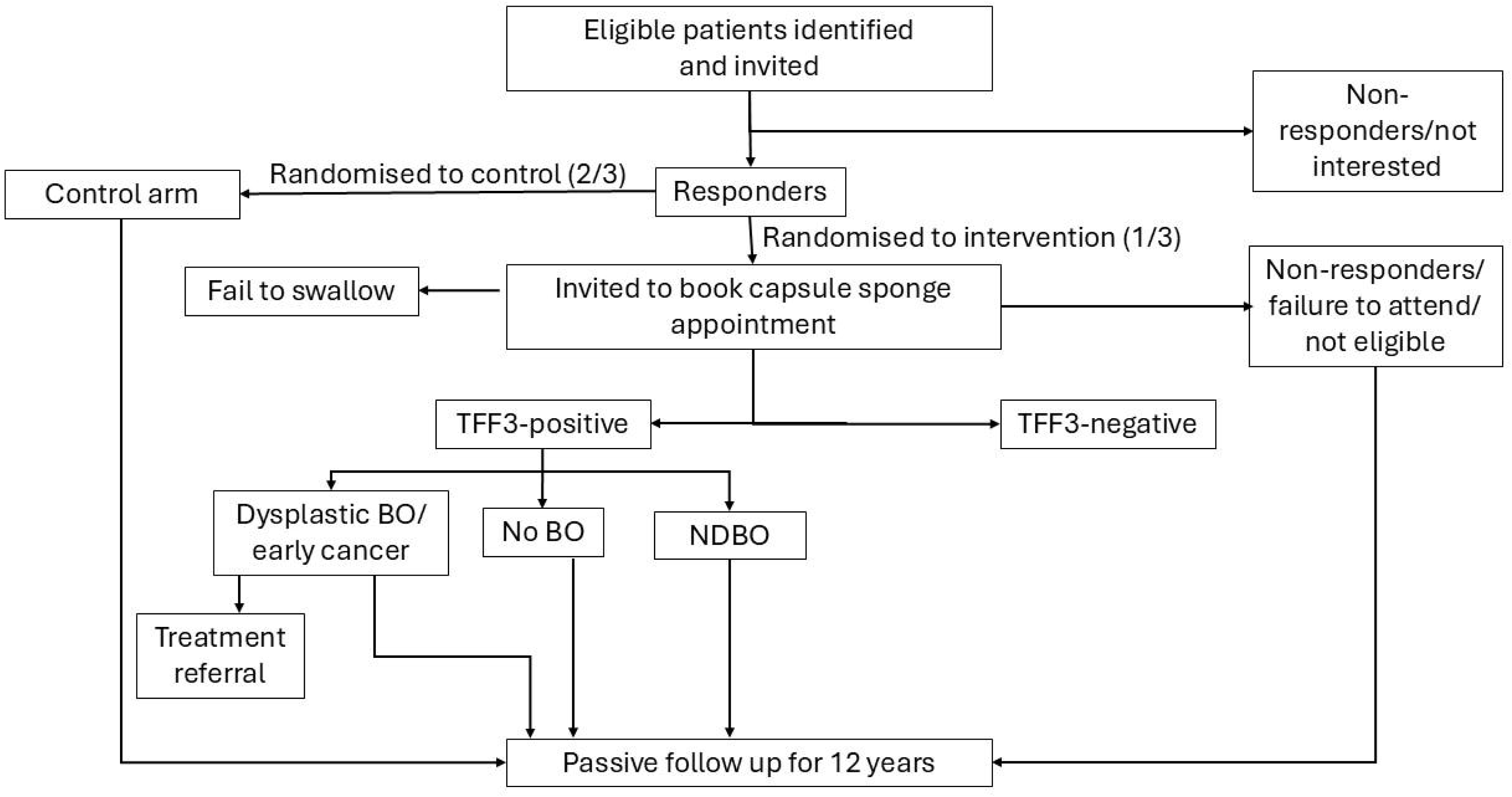

## Methods: Participants, interventions and outcomes

### Trial setting

The trial is currently recruiting across England and Wales, with future recruitment in Scotland and Northern Ireland planned. Recruitment started 6^th^ November 2024, and is currently scheduled to end on 18^th^ December 2026, though this may be extended. The study will take place in mobile diagnostic units which move to multiple locations. Mobile units have been successfully used in lung cancer screening(17), as well as in the DELTA capsule sponge screening study(18). The mobile units will be strategically located within 25 miles of secondary care endoscopy units which have been identified to support the Screening Trial, for safety purposes in case of a sponge detachment, a very rare serious adverse event. The secondary care endoscopy units were chosen to cover a range of locations with diverse populations, which had capacity to perform additional endoscopies, and were able to organise the necessary contracts and agreed prices with the BEST4 Trial.

### Characteristics of the people who are needed for the trial

| **Characteristic** | **The people we would expect to see included** |
|---|---|
| Age | Ages 55-79 (male at birth), 66-79 (female at birth). Oesophageal cancer incidence rates increase with age, however the goal of screening is to detect Barrett’s oesophagus, a precursor to oesophageal adenocarcinoma; we therefore want to screen individuals before they develop cancer. |
| Sex | Male and Female at birth. Oesophageal cancer rates are higher in males than females; this is reflected in the different age eligibility criteria by sex at birth. |
| Gender | Men and Women, including transgender and non-binary individuals |
| Race, ethnicity and ancestry | Rates of oesophageal cancer are higher in England in White individuals compared to Black or Asian individuals(19). The trial will aim to recruit a representative sample of individuals who have reported symptoms and/or medication use for heartburn, acid reflux or indigestion. |
| Socioeconomic status | Rates of oesophageal cancer are higher in England in individuals in the most deprived quintile(19). Stakeholders have specifically targeted regions of lower socioeconomic status in an active effort to engage a population who are often underrepresented in research. |
| Geographic location | Representative of the eligible population in England. By performing the screening in mobile vans, we are ensuring people living in rural areas are able to participate in the study without facing barriers commonly experienced in trials. |

### Eligibility criteria for participants

To be eligible for inclusion in the Heartburn Health cohort, in which the BEST4 trial is run, individuals must be UK residents who have given electronic informed consent to participate. They must be males aged 55–79 years or females aged 65–79 years (sex at birth), who have self-reported symptoms and/or medication use for heartburn, acid reflux or indigestion. The difference in eligible ages is due to differences in risk; post-hoc analyses of the BEST3 trial showed that restricting eligibility to these ages would identify individuals with >5% risk of BO/OAC(20). Additionally, they must have a mobile phone number; however, individuals without a mobile number can self-refer via the website in response to an advert.

Individuals in Heartburn Health must meet the following criteria to be eligible for the BEST4 Screening Trial: they must self-report regular symptoms of heartburn, acid reflux or indigestion in the last six months and/or confirm regular use of a prescription or over-the-counter acid suppressant medication in the last six months. Additionally, they must express interest in a capsule sponge test in the online enrolment form.

Exclusion criteria are self-reporting any of the following: difficulty swallowing pills, a previous diagnosis of BO, an upper gastro-intestinal endoscopy in the last 3 years, a capsule sponge procedure in the last 3 years, a diagnosis of oesophageal cancer, and a prior surgical intervention to the oesophagus or upper stomach.

### Eligibility criteria for sites and those delivering interventions

The secondary care endoscopy units supporting the trial were chosen to cover a range of locations with diverse populations, to have capacity to perform additional endoscopies, and to be able to organise the necessary contracts and agreed prices with the BEST4 Trial. The capsule sponge test will be performed by a trained nurse or healthcare professional who has been assessed and deemed competent by the Cambridge Clinical Team to carry out the procedure independently.

### Who will take informed consent?

Informed electronic consent will be obtained from each participant in a two-phased approach. In the initial phase, participants will be consented into Heartburn Health electronically, via statements embedded in an online enrolment form. Participants will be consenting to long term related health data collection and future contact for participation in future research opportunities.

In the second phase, participants’ eligibility for the BEST4 Screening Trial will be assessed, along with an assessment of their willingness to have a capsule sponge procedure if it became available in their local area. After randomisation, participants randomised to the intervention arm will receive the Screening Trial information by text message, and be asked to book an appointment. Polish translations of the documentation will be linked in the electronic invitations. Electronic consent will be obtained at the time of the capsule sponge appointment before any procedures are performed. Participants will have the opportunity to discuss the nature and objectives of the trial, and possible risks associated with their participation with a mobile unit staff member and, if required, a member of the Cambridge Clinical team overseeing all procedures and clinical results. A language line will be available in the mobile units, allowing approved interpreters in any language to be available at the time of capsule sponge appointments, in case they are needed to aid in consent for the capsule sponge procedure. As per the Zelen design, those randomised to usual care will not be contacted further regarding their involvement as a control.

### Additional consent provisions for collection and use of participant data and biological specimens

The BEST4 trial team will also develop a longitudinal bioresource of residual samples from capsule sponges (formalin fixed paraffin embedded blocks and slides, leftover extracted DNA, electronic images of capsule sponge materials), as well as blood samples suitable for nucleic acid biomarkers including ctDNA and plasma proteins from individuals who undergo endoscopy. Consent for storing samples in the bioresource and for future use of these samples is obtained at the same time as consenting to undergo a capsule sponge test.

## Intervention and comparator

### Intervention and comparator description

Intervention arm participants will be asked not to eat or drink for 4 hours prior to their appointment. Participants will also be advised in the Participant Information Sheet (PIS) they can continue to take their daily prescribed medication except anticoagulant medication. Specific instructions for participants on anticoagulation medication will be available in the PIS (see **Supplement**).

During their appointment, participants will provide informed consent, have their medical history data collected (including smoking status), have a medication review, have their vital signs (blood pressure and pulse) collected at the nurse’s discretion, and have their height and weight measured; if it is not possible to collect height and weight during the appointment, self-reported data will be accepted. Before the procedure, staff will assess clinical contraindications for the capsule sponge procedure and confirm the participant is suitable; individuals who have taken anticoagulant medication or eaten in the past 4 hours will not have the procedure performed at that appointment, and will be rescheduled.

The capsule sponge test will be administered according to the manufacturer’s instruction for use. Once collected, the sponge is placed in a sample collection pot containing preservative and dispatched from the mobile unit sites to the central, accredited Cyted laboratory for analysis. All capsule sponge tests will be processed by the Cyted laboratory and analysed for H&E, TFF3, and for TFF3-positive samples, p53 and atypia, as per the BEST4 Laboratory Manual. Cyted will report sponge results within 14 working days of receipt of sample to the BEST4 clinical team, unless it is a complicated case, requiring a second review or additional sections.

A flowchart showing follow-up after the capsule sponge test is provided in **Figure 2**. The University of Cambridge Clinical Team will be responsible for reviewing sponge results and arranging appropriate follow up, including endoscopies via the NHS electronic referral system at their local participating secondary care site.

**Figure 2:**
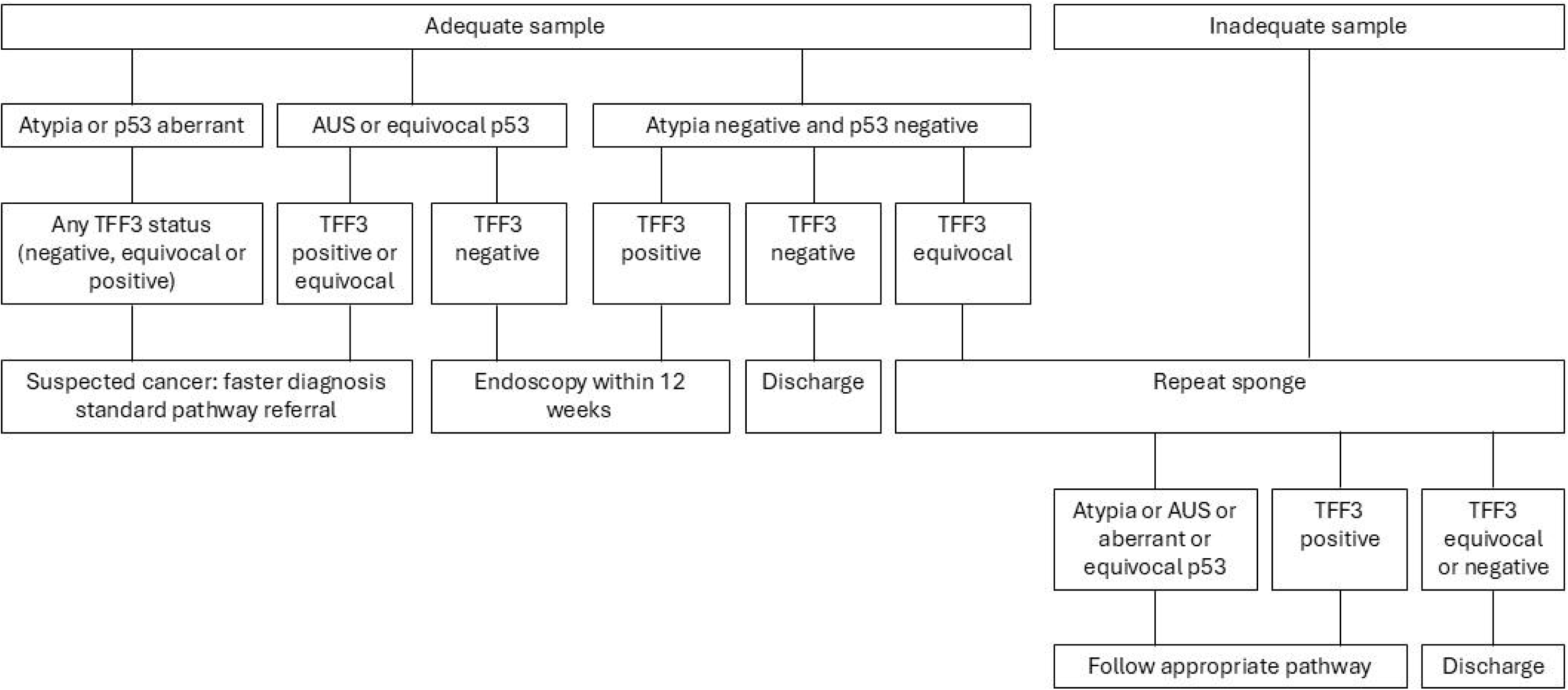

#### TFF3 negative

Individuals whose capsule sponge was negative for all of TFF3, atypia and p53, with no other clinical findings, will be informed via text message, and their GP will not be informed. If the TFF3 result is negative and either the atypia or p53 result is equivocal or positive, they will be referred to endoscopy, either on the suspected cancer: faster diagnosis standard pathway (if either atypia or p53 positive) or as a non-urgent referral, as in **Figure 2**. If the TFF3 result is negative but there are other clinical findings which are not relevant to the trial e.g. evidence of ulcer slough or eosinophilic oesophagitis, the participant will be sent a letter, and their GP will be informed.

#### TFF3 equivocal

If the TFF3 result is equivocal and there is either atypia, atypia of undetermined significant or aberrant of equivocal p53, they will be referred to endoscopy on the suspected cancer faster diagnosis standard pathway or Devolved Nations equivalent. If it is negative for both atypia and p53, they will be offered one repeat sponge; if the second sponge is also inadequate, they will be informed of the result but not offered another test.

#### TFF3 positive

If the TFF3 result is positive, and the sample is p53 and atypia negative, they will be referred to endoscopy as a non-urgent referral ideally within 12 weeks, though this will depend on endoscopy waiting lists. If either the p53 is aberrant or equivocal, or there is atypia of undetermined significant/equivocal, or “dysplasia” is mentioned (e.g. dysplasia suspected), they will be put on the suspected cancer: faster diagnosis standard pathway. The participant’s GP will only be informed of TFF3-positive results meeting the criteria for a suspected cancer: faster diagnosis standard pathway referral.

#### Inadequate sample

Individuals whose initial capsule sponge result was inadequate (usually due to insufficient cell collection or an incomplete swallow) will be sent a text message inviting them to book a repeat test. Individuals who have a second inadequate result will be notified but not be offered further tests, and their GP will not be informed.

For anyone referred to endoscopy, whole blood and a blood spot card will be collected prior to endoscopy for future translational studies. Secondary care sites will report endoscopy results to participants as per usual local procedures, as well as reporting outcomes to the BEST4 study team. Follow-up after endoscopy will follow standard of care guidelines.

The “usual care” arm consists of no screening invitation. If participants report symptoms to their GP, routine NHS clinical guidance will be followed, under which they may be referred to undergo endoscopy or capsule sponge screening, depending on local availability.

### Criteria for discontinuing or modifying allocated intervention/comparator

If participants are unable to swallow the capsule sponge on their first attempt, they will be offered a second attempt. A maximum of 2 attempts is allowed per appointment. A participant may withdraw their consent at any time; if this occurs before the capsule sponge test is performed, they will not undergo the procedure. Additionally, if there a newly identified contraindication for capsule sponge testing at the appointment, they will not undergo the procedure.

### Strategies to improve adherence to intervention/comparator

Individuals identified as potentially eligible for Heartburn Health by SMS text message by iPLATO, a trusted third party. Short participant-facing videos, co-designed with PPI input, were developed to improve understanding, support informed decision-making, and increase uptake of invitations to join Heartburn Health, particularly among individuals less likely to engage with text-based materials. Additionally, in order to increase uptake among participants randomised to the capsule sponge arm, only individuals who express an interest in having a capsule sponge test are eligible for BEST4. Capsule sponge appointment attendance will be closely monitored, and if participants with a high-risk positive capsule sponge result do not attend endoscopy, they are followed up by the BEST4 clinical team, who emphasize the importance of attending endoscopy. Additionally, for individuals with a high-risk result, their GP is informed that the participant had a high-risk result and has been referred to endoscopy.

### Concomitant care permitted or prohibited during the trial

Participants will be advised in the Participant Information Sheet that they can continue to take their daily prescribed medication except anticoagulant medication, for which specific instructions are provided. There are no other restrictions on the participants once they have been determined to be eligible and enrol in the study.

### Ancillary and post-trial care

Any ancillary care required during the trial will be provided to participants free of charge. Post trial care will be provided to the participants by the NHS. The trial is insured by the trial Sponsor, who would be responsible for any compensation for trial-related harm.

### Outcomes

The two co-primary endpoints are: 1) the incidence of stage II+ or fatal OAC (including cancers with unknown stage, or arising at the gastro-oesophageal junction); and 2) death from OAC (including gastro-oesophageal junction cancers). Kaplan-Meier analyses will be used for both, with time-to-event calculated as time from randomisation to the event, or to end of follow-up if no event occurs; intention-to-treat (ITT) analyses will test for differences between arms using a log-rank test.

Secondary and exploratory outcomes are listed under Objectives {10} above (OAC/GOJ-cancer mortality; Barrett’s neoplasia detection rate; health-economic impact; screening/endoscopy uptake; additional exploratory biomarker and questionnaire-based outcomes).

Cancer incidence, stage at diagnosis, and death from oesophageal cancer will all be collected from the National Disease Registration Service, part of NHS England, for participants in England. For participants in Wales, these will be collected from the Welsh Cancer Intelligence and Surveillance Unit. If participants are recruited in Scotland, cancer incidence and stage of diagnosis will come from Public Health Scotland, and death from oesophageal cancer from the National Records of Scotland. If participants are recruited in Northern Ireland, cancer incidence, stage of diagnosis and death from oesophageal cancer will come from the Northern Ireland Cancer Registry.

### Harms

Individuals can report adverse events straightaway to the clinical staff at the appointment, and are provided with a mobile phone number for the clinical team to contact if they have any concerns after leaving. Since all procedures in this trial are routinely used within the NHS either as part of standard care or NHS pilots, only adverse events of special interest occurring within 7 days of the capsule sponge or endoscopy will be reported. Specifically, following a capsule sponge, capsule sponge detachments, inability or difficulty removing the sponge and laceration at the back of the throat will be reported, and following endoscopy, bleeding from an endoscopy biopsy site which did not require hospital admission, and perforation or tear of the oesophagus which did not require hospital admission. All severe adverse events occurring within 7 days of a capsule sponge or endoscopy will be collected. The assessment of causality and expectedness will be performed by the PI and CI or their delegate.

### Participant timeline

Participants are enrolled into the Heartburn Health cohort, complete eligibility/interest questions, and (if eligible and interested) are randomised 2:1 to control or intervention. Intervention-arm participants are invited to a capsule sponge appointment at a Mobile Diagnostic Unit; results are returned via the pathway described under Plans for assessment and collection of outcomes {25a}, with confirmatory endoscopy for relevant results. After results and any referral endoscopies are complete, the active phase ends and only passive follow-up continues: OAC diagnosis and death data are extracted from the National Disease Registration Service (and Devolved Nation equivalents, see Outcomes {16}) annually for up to 12 years from the trial recruitment start date. Analyses will be performed using data at 4.5, 6, 9 and 12 years after the first participant is randomised, using a conditional strategy (**Figure 3**).

**Figure 3:**
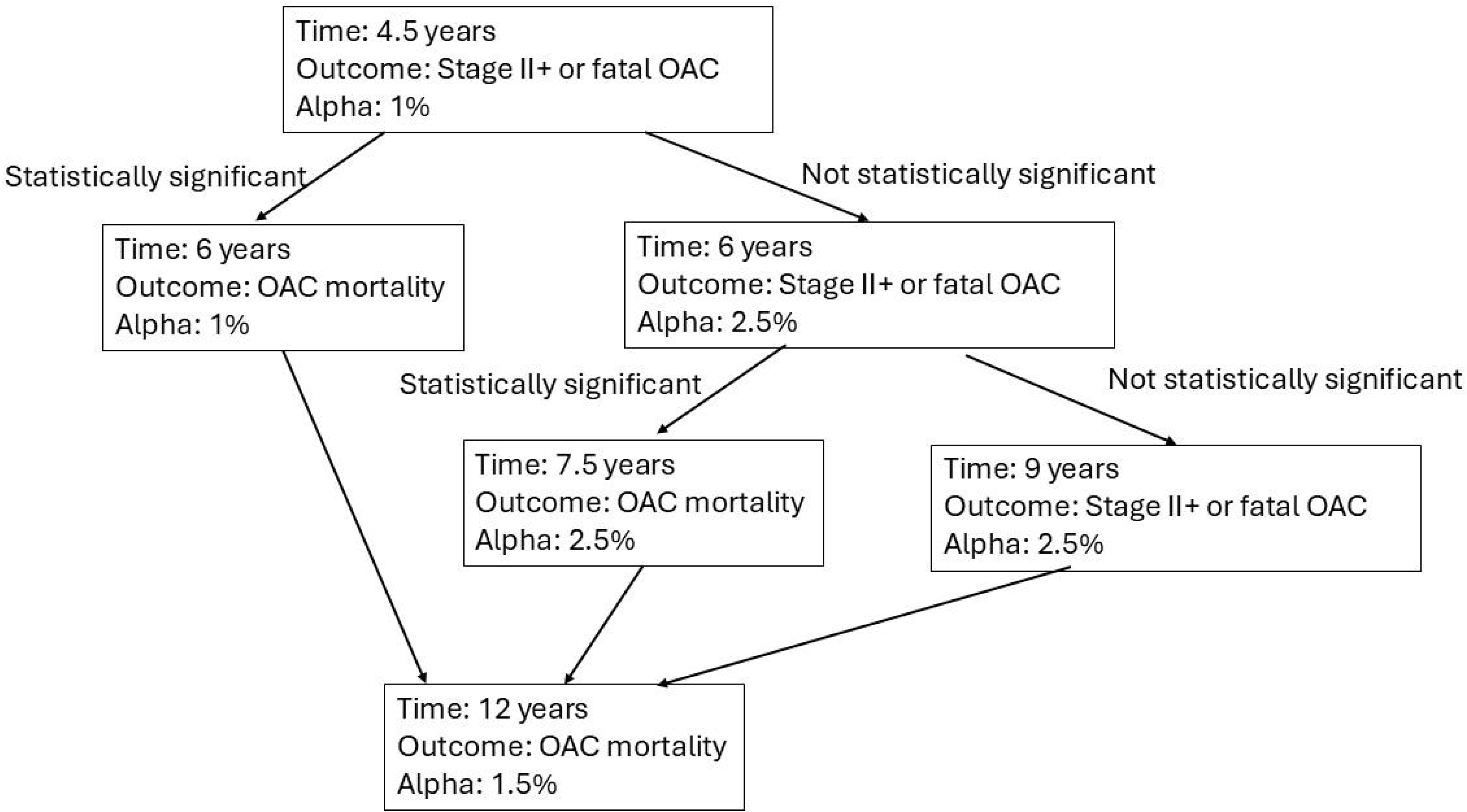

### Sample size

The sample size calculation was based on modelling, described in detail elsewhere(21). In brief, a simple natural history model for OAC was developed, modelling the underlying state for each individual over a 12-year period, with and without screening. A range of values was assessed for transition probabilities, baseline prevalence in each natural history state, capsule sponge uptake among those invited, and capsule sponge test sensitivity. This modelling showed at least 94% power to detect a reduction in OAC mortality at 12 years, and in many scenarios >80% power for the analysis of stage II+ or fatal OAC at 5.5 years, and for mortality at 7.5 years.

### Recruitment

Recruitment started 6^th^ November 2024, and will continue until December 2026, though this may be extended. iPLATO, a trusted NHS primary care digital patient engagement provider, will invite participants to join Heartburn Health via a text message from ‘NHSresearch’, including a link to enrol. To recruit at least 250,000 individuals into Heartburn Health, we plan to identify and invite 10 million individuals. Potential participants will primarily be identified via centralised NHS identification using the Personal Demographic Service (PDS) or Devolved Nations equivalent; in England, NHS DigiTrials will facilitate access to PDS to identify eligible individuals, then securely extract and share patient details with iPLATO for text invitations. Individuals who have applied for the National Data Opt-out are automatically excluded prior to PDS data extraction. Additionally, stakeholders including NIHR BioResource, Our Future Health, NIHR Be Part of Research and Boots UK Limited will publicise Heartburn Health and encourage individuals to self-enrol via the study website.

Stakeholders have specifically targeted regions of lower socioeconomic status (SES) in an active effort to engage an audience that is underrepresented through digital recruitment routes, and all recruitment campaign messaging and visuals were co-created and tested with diverse groups, reflecting a range of ethnic backgrounds and SES.

## Assignment of interventions: randomisation

### Sequence generation: who will generate the sequence

Prior to the recruitment of any individuals, the trial statistician generates the randomisation list using a randomisation module programme in R version 4.1.2.

### Sequence generation: type of randomisation

Randomised block randomisation is used, with block sizes of 6, 9 and 12. There are no stratification variables.

### Allocation concealment mechanism

The list of participants to be randomised will be entered into the custom randomisation script developed by the trial statistician, which will assign each participant a unique study ID. Each study ID corresponds to a pre-generated allocation in the randomisation list. As participants are randomised as a group, the allocation of an individual participant cannot be known or selected in advance. The randomisation list is stored in a secure environment, only accessible by unblinded authorised study staff.

### Implementation

If Heartburn Health participants meet the BEST4 eligibility criteria and operational requirements (e.g. recruitment is open in their geographical area), they will be identified for inclusion in BEST4. After identifying eligible participants, a group of participants will be randomised together based on operational requirements, such as the number of available slots. An individual who was not involved in generating the randomisation sequence will sequentially assign eligible individuals to their randomisation group according to the pre-generated allocation sequence.

## Assignment of interventions: blinding

### Who will be blinded

Since individuals allocated to the control arm will not be contacted, staff at the sites will know that all participants they interact with are in the intervention arm. Similarly, participants in the intervention arm will not be blinded. Since the outcome data comes from external sources (national registries), outcome assessors will be blinded.

### How will be blinding be achieved

Outcome assessors will be blinded, since the outcomes are coming from external sources (national registries).

### Procedure for unblinding if needed

Since both clinical staff and the participants are not blinded, no procedure for unblinding is needed.

## Data collection and management

### Plans for assessment and collection of outcomes

All capsule sponge samples are processed by the Cyted laboratory and analysed for H&E, TFF3, and (for TFF3-positive samples) p53 and atypia, as per the BEST4 Laboratory Manual. The University of Cambridge Clinical Team centrally reviews sponge results in the BEST4 Trial Database and arranges appropriate follow-up, including endoscopies via the NHS electronic referral system. Cyted reports sponge results within 14 working days of receipt of sample, unless it is a complicated case. Follow-up pathways differ by result (TFF3 negative/equivocal/positive, or inadequate sample), determining whether participants are informed by text/letter, referred to endoscopy via a non-urgent or suspected-cancer pathway, or offered a repeat test (**Figure 2**). Trial outcomes such as cancer incidence, stage and mortality will be collected from national registries (see Outcomes {16}).

The staff working on the mobile units are trained in data entry, as are staff at the NHS Trusts, who provide endoscopy data. The data is cleaned and undergoes quality assurance checks at QMUL. The data collection forms/CRFs can be accessed by a restricted number of people from a RedCap database, stored at QMUL.

### Plans to promote participant retention and complete follow-up

Once everyone has been informed of their results and had any referral endoscopies, the active phase of the trial ends, with only passive follow-up data collected beyond this point. Oesophageal cancer diagnosis and death data from all individuals enrolled in the trial will be extracted from the National Disease Registration Service (NDRS) and devolved nation equivalents annually for up to 12 years from the trial recruitment start date.

### Data management

Data entry training was provided for the mobile unit staff, secondary care staff and Cambridge clinical team, via presentations, in person sessions and training videos. Extensive quality assurance checks are performed by the Trial team at QMUL.

### Confidentiality

Individuals who are potentially eligible for Heartburn Health will be identified via centralised NHS identification using the Personal Demographic Service (PDS, or Devolved Nations equivalent). NHS DigiTrials recruitment services will then facilitate access to PDS to identify eligible individuals in the geographical areas the study is taking place. Once an eligible cohort is identified, NHS DigiTrials will securely extract and share patient details with iPLATO, a trusted third-party responsible for sending text invitations. Individuals who have applied for National Data Opt-Out will automatically be excluded prior to PDS extraction.

Regarding capsule sponge results, participants whose results are TFF3-negative with no other clinical findings are informed via text message and their GP is not informed; GPs are informed only for results meeting criteria for referral pathways (e.g. suspected-cancer fast-track referral), or where there are other clinical findings unrelated to the trial. All identifiable data are stored on a secure data storage site at QMUL, where each file can only be accessed by specified people who require access to the file.

## Statistical methods

### Statistical methods for primary and secondary outcomes

Kaplan-Meier analyses will be used to assess the co-primary endpoints of (i) stage II+ (including unknown stage) or fatal OAC (morbidity) and (ii) OAC mortality. Time-to-event will be calculated as time from randomisation to the event, or to the end of follow-up if no event occurs. For participants who wish to withdraw, there are two withdrawal options: partial withdrawal, where participants withdraw from future contact regarding research studies, but allow continued passive follow up of health information from registry data, and total withdrawal, where participants withdraw consent both for future contact and further passive follow up from registry data. A complier average causal effect (CACE) analysis will also be performed, where compliers are defined as those who attended screening, estimated using a latent class approach under exclusion restriction and monotonicity assumptions(22).

### Who will be included in each analysis

Intention-to-treat analyses will be performed using all randomised participants, testing for differences between the two trial arms using a log-rank test.

### How missing data will be handled in the analysis

Individuals who do not have an incident oesophageal cancer or oesophageal cancer mortality recorded in a national registry will be assumed not to have developed an incident oesophageal cancer/died from oesophageal cancer. Individuals with missing cancer stage at diagnosis will be classified as stage II or above.

### Methods for additional analyses (e.g. subgroup analyses)

For secondary analyses, hazard ratios with 95% confidence intervals will be obtained from Cox regression models, with and without adjustment for covariates that may influence risk of OAC (age, sex, BMI, family history of OAC, family history of BO, and duration of GORD). The positive predictive value (PPV) of capsule sponge screening will be calculated in two ways: first, as the proportion of screened individuals with dysplastic BO or intramucosal OAC diagnosed via endoscopy following a positive capsule sponge screen, divided by the number of screened individuals with dysplastic BO or intramucosal OAC; and second, using all individuals diagnosed with BO instead of dysplastic BO.

### Interim analyses

A viability analysis will take place 12 months after the first participant is randomised, with 4 measures of interest: the number randomised in the previous 6 months, uptake of capsule sponge test among those recruited in the first 10 months, detection of BO among participants who swallowed a sponge, and detection of dysplastic BO or intramucosal cancer among participants who swallowed a sponge. If two or more of these measures are below pre-specified thresholds, the trial safety committee will discuss stopping the trial, or reconsidering the viability of the study at a subsequent meeting. These viability results will be available to the independent data monitoring committee, the trial steering committee and the trial management group.

Efficacy analyses will be performed using data at 4.5, 6, 9 and 12 years after the first participant is randomised, using a conditional/alpha-spending strategy: at 4.5 years, testing for stage II+ or fatal OAC (alpha 1%); the subsequent tests at 6, 9 and 12 years follow a pre-specified decision tree depending on earlier results, with the overall alpha for the primary outcome being 5% (1% + 2.5% + 1.5%). The interim results will be available to the independent data monitoring committee, the trial steering committee, the trial management group and the trial statisticians. If the trial team thinks the trial should be paused or stopped, they will report this to the Trial Sponsor. Modifications to the trial are approved by the trial management group.

### Protocol and statistical analysis plan

The protocol and statistical analysis plan will be posted as an online appendix alongside the publication of trial results.

## Oversight and monitoring

### Composition of the coordinating centre and trial steering committee

The Trial Steering Committee is comprised of the lead investigators of BEST4, Chief Investigators, BEST4 Trial managers at Queen Mary University of London (QMUL), as well as 7 independent members, including an epidemiologist with expertise in Barrett’s oesophagus and oesophageal cancer, 3 clinicians, an independent statistician, and 2 patient representatives. The trial steering committee will provide overall supervision of the trial, will monitor trial progress and conduct, and advise on scientific credibility.

The coordinating centre at QMUL, comprising trial managers, clinical trial coordinators, a clinical trial assistant, a participant patient navigator, a behavioural scientist, statisticians, a project lead, and a data monitor will manage and monitor all aspects of the set-up of the BEST4 Screening Trial.

### Composition of the data monitoring committee, its role and reporting structure

The independent data monitoring committee (IDMC) will undertake interim review of the trial’s progress including updated figures on recruitment, data quality, adherence to protocol and follow-up, and main outcomes and safety data, and advise the Trial Steering Committee on the conduct of the trial. Specifically, they will (i) monitor evidence for treatment differences in the main efficacy outcome measure, (ii) monitor evidence for treatment harm, (iii) assess the impact and relevance of external evidence, (iv) decide whether to recommend that the trial continues to recruit participants or whether recruitment should be terminated either for everyone or for some participant subgroups, (v) decide whether trial follow-up should be stopped early, (vi) assess data quality and completeness, (vii) monitor recruitment figures and losses to follow-up, (viii) monitor compliance with the protocol by participants and investigators, (ix) monitor planned sample size assumptions, including a priori assumptions about the control arm event rate, (x) suggest additional data analyses if necessary, (xi) advise on protocol modifications proposed by investigators or sponsors, and (xii) monitor compliance with previous IDMC recommendations.

The IDMC will meet at least twice a year for the first 6 years and once a year in years 7-13, with interim meetings at the request of the IDMC. The IDMC will include two statisticians to provide independent statistical expertise, in addition to members with clinical expertise. Membership of the IDMC was recommended by the chief investigator and ratified by Cancer Research UK. Due to the study duration (13 years), membership may change over the course of the study. The IDMC will report its recommendations in writing to the Trial Steering Committee or sponsors’ representative.

### Frequency and plans for auditing trial conduct

A mixture of on-site visits, remote visits and central monitoring will be utilised throughout the trial. On-site visits will be conducted by the Trial Monitor or a delegate, and will allow for data to be verified against source documents. The on-site visit will ensure that essential documents are present in the Investigator Site File, verify medical devices are delivered, stored and administered appropriately, and confirm that resources and training are adequate.

Remote visits will be conducted by the Trial Monitor or their delegate, and will be conducted by telephone or MS Teams calls. These visits will allow the site to confirm that essential documents are present in the Investigator Site File, review the progress of recruitment and participants in the trial, ensure that staff training and delegation records are being maintained, and review actions from previous visits. Centralised monitoring will be conducted by a named delegate of the Cancer Prevention Trials Unit at Queen Mary University of London, and will review data completeness and quality.

The Trial monitor and monitoring delegate will be GCP trained, in addition to completing a monitoring competency assessment, reading relevant SOPs and study-specific SOPs, and familiarising themselves with the Monitoring Plan. Additionally, they will be trained in using the relevant tools, forms and report templates.

Mobile units will be monitored 2-4 weeks after the first participant consents, with subsequent visits every 8-12 weeks initially, or every 8-16 weeks after 4 visits, if no major issues arise. Secondary care hospitals will be monitored 4-12 weeks after the first participant’s endoscopy procedure, then every 6-18 months unless no new participants have undergone endoscopy since the previous monitoring visit, in which case the monitoring visits will be every 12-24 months. Cyted Ltd will be monitored on site within 6-12 weeks of the first sample being received, then every 5000 samples or 4 months, whichever occurs first.

### Protocol amendments

When potential protocol amendments arise, they are initially discussed by the Trial Management Group. Any potential amendments which would impact participants are then referred to the PPI panel for discussion and approval, before the changes are communicated to the REC for approval.

## Dissemination policy

Trial results will be published in a peer-reviewed scientific journal, and presented at a scientific conference. Results will be reported to trial participants and the public via the BEST4 website, and via social media channels in collaboration with our funders.

## Discussion

Previous trials have shown that capsule sponge screening can detect more BO than usual care, however it is not known whether this will translate into a reduction in OAC morbidity and mortality. The pathway to a mortality reduction would be through the identification and treatment of dysplastic BO, preventing progression to cancer, and through finding OAC at an earlier stage among individuals undergoing surveillance for BO, where survival is better. The BEST4 Screening Trial is needed to assess whether offering capsule sponge screening can reduce OAC mortality. It will additionally establish a long-term bioresource of a cohort with GORD who are willing to participate in research and provide longitudinal clinical samples to help researchers understand the neoplastic process in OAC, called Heartburn Health.

If screening for BO was rolled out nationally, the population requiring surveillance for non-dysplastic BO (NDBO) would be many times larger, with 10-times as much BO detected when offering capsule sponge screening in the BEST3 trial compared to usual care. This would have substantial implications for the NHS; under NICE guidelines individuals with NDBO are recommended to undergo endoscopic surveillance every 2–5 years. Alongside the BEST4 Screening Trial, the BEST4 Surveillance Trial is therefore being undertaken, to assess whether capsule sponge testing can be used for surveillance of individuals with NDBO instead of endoscopy. Participants in the BEST4 Screening Trial diagnosed with NDBO will be invited to join the BEST4 Surveillance Trial, which aims to recruit 1100 individuals.

Even if cancers are not prevented, patients who are diagnosed at an early stage may be able to undergo endoscopic therapy rather than chemotherapy and oesophagectomy, in addition to having better survival. This would substantially reduce the morbidity associated with treatment; short- and long-term health-related quality of life are deeply affected after an oesophagectomy, whereas endoscopic treatment of early stage cancer results in a low risk of recurrence and few adverse events.

In the past, it has taken many years for new technology to be implemented within the NHS; for example, FIT testing for bowel cancer screening and HPV testing for cervical screening. By evaluating the incidence of stage II+ or fatal OAC in addition to OAC mortality, the study is powered to detect a significant difference earlier, allowing planning and piloting of screening within the NHS whilst awaiting the mortality result. There is no current plan to offer screening to those in the control arm if the trial shows a significant mortality effect at 6 or 7.5 years; however, such a result may trigger the roll-out of a national screening programme, in which case some control-arm participants may be offered screening before the 12-year mortality analysis.

There are many anticipated challenges. Ideally trial participants should represent the population who may be offered the intervention if the trial was successful; however, the ‘healthy volunteer’ effect in trials is well documented, where trial participants are healthier than the population who would be eligible for the intervention. The trial is taking place across the whole of England and Wales, with future recruitment in Scotland and Northern Ireland planned, to ensure as broad representation as possible; however, funding mechanisms and governance differ across each country, increasing the complexity of setting up the trial. Although the initial capsule sponge appointment takes place outside of the NHS, individuals who require an endoscopy receive it within the NHS.

Recruitment for trials is challenging, with a decrease in trust in medical research believed to contribute to recruitment challenges, and some individuals concerned about deception and exploitation. Recruitment for prevention trials is particularly challenging, since eligible individuals feel well, and therefore study participation is not a priority for them. An additional challenge is that the general population is not familiar with the technology used in this study; the majority of participants will be identified by iPLATO and sent a text message inviting them to participate, but there is suspicion of unexpected text messages due to the large amount of spam messages received.

To reduce inequalities in recruitment, short participant-facing videos were developed through a PPI-informed co-design process, and stakeholders have specifically targeted regions of lower socioeconomic status in an active effort to engage audiences underrepresented through digital recruitment routes, with recruitment campaign messaging and visuals co-created and tested with diverse groups reflecting a range of ethnic backgrounds and socioeconomic status.

Capsule sponge screening has been shown to increase the amount of Barrett’s oesophagus diagnosed by 10-fold over usual care. The BEST4 Screening Trial will provide crucial evidence on whether the increase in diagnosed Barrett’s oesophagus translates to a reduction in oesophageal adenocarcinoma morbidity and mortality, which is urgently needed to inform clinical guidelines on whether screening for Barrett’s oesophagus should be recommended as part of routine care for high-risk individuals.

## Trial status

Recruitment began 6th November 2024, and is scheduled to run until 18th December 2026, though this may be extended.

## Data Availability

Certain de-identified data will be available for research, along with a data dictionary or codebook, subject to review of a data access application.

## Abbreviations

BEST3: Barrett’s oESophagus Trial 3
BEST4: Barrett’s oESophagus Trial 4
BMI: body mass index
BO: Barrett’s oesophagus
CACE: complier average causal effect
CRF: case report form
GOJ: gastro-oesophageal junction
GORD: gastro-oesophageal reflux
GP: general practice
IDMC: independent data monitoring committee
IM: intestinal metaplasia
IMC: intramucosal carcinoma
NDRS: National Disease Registration Service
NHS: National Health Service
OAC: oesophageal adenocarcinoma
PDS: Personal Demographic Service
PIS: Participant Information Sheet
PPI: Patient and public involvement
QMUL: Queen Mary University of London
RCT: randomised controlled trial
SMS: short message service
TFF3: trefoil factor 3

## Declarations

## Acknowledgements

Not applicable.

## Authors’ contributions

**Conceptualisation:** Rebecca C. Fitzgerald, Peter D. Sasieni

**Formal analysis:** Rebecca Landy, Adam Brentnall, Wayne Tam, Peter D Sasieni Funding acquisition: Peter D. Sasieni, Rebecca C. Fitzgerald

**Investigation:** Claire Levermore, Abby Sharp, Irene Debiram Beecham, Thomas Round, Peter D. Sasieni, Rebecca C. Fitzgerald

**Project administration:** Claire Levermore, Abby Sharp, Irene Debiram Beecham, Rebecca C. Fitzgerald, Peter D. Sasieni

**Software:** Rebecca Landy, Peter D. Sasieni

**Writing – original draft preparation:** Rebecca Landy, Adam Brentnall

**Writing – review and editing:** Claire Levermore, Wayne Tam, Abby Sharp, Irene Debiram Beecham, Thomas Round, Stephen Morris, Peter D. Sasieni, Rebecca C. Fitzgerald

All authors read and approved the final manuscript.

## Ethics approval and consent to participate

Ethics approval was provided by South Birmingham Research Ethics Committee (24/WM/0017), for data collection in England and Wales. If recruitment were to be undertaken in Scotland, this would be covered by this ethics approval, though separate approvals may be required for Northern Ireland.

## Consent for publication

Not applicable

